# Privacy-aware on-premises facial analysis to assist rare genetic disease diagnosis: integrating the Mondo Disease Ontology into GestaltMatcher with NGPsuite

**DOI:** 10.64898/2026.12.03.26369623

**Authors:** Hiroyuki Mishima, Tzung-Chien Hsieh, Toyofumi Fujiwara, Terue Takatsuki, Atsuko Yamaguchi

**Affiliations:** Department of Human Genetics, Atomic Bomb Disease Institute, Nagasaki University, Nagasaki, Japan; Leading Medical Research Core Unit, Graduate School of Biomedical Sciences, Nagasaki University, Nagasaki, Japan; Institute for Genomic Statistics and Bioinformatics, University Hospital Bonn, Rheinische Friedrich-Wilhelms-Universität Bonn, Bonn, Germany; Database Division for Life Science, BioData Science Initiative, National Institute of Genetics, Research Organization of Information and Systems, Chiba, Japan; Independent Researcher, Oakton, Virginia, USA; Faculty of Design and Data Science, Tokyo City University, Tokyo, Japan

## Abstract

**Motivation:** Artificial intelligence-driven facial analysis has been shown to be useful for prioritizing rare genetic diseases. Although existing cloud-based services maintain rigorous security standards, strict institutional data governance policies often restrict the transfer of sensitive facial images to external servers. While on-premises solutions like NGPsuite address these barriers by enabling local analysis, their reliance on flat disease databases—such as OMIM—limits hierarchical reasoning, subtype resolution, and interoperability with other phenotype-driven diagnostic tools.

**Implementation:** We present a major update to NGPsuite (version 0.2.0) that incorporates the Mondo Disease Ontology as the core disease identifier for the GestaltMatcher backend. We developed a data-processing pipeline that mapped 98.5% of the GestaltMatcher Database (GMDB) reference cases to Mondo IDs, addressing complex disease subtypes and statically resolving chromosomal disorders which cannot be represented by single genes, all without altering the core image-processing model. The updated platform provides a privacy-aware browser-based graphical user interface featuring hierarchical syndrome ranking (including 1- and 2-level higher terms), multilingual clinical labels, and direct interoperability with external knowledge bases such as PubCaseFinder and the PanelSearch virtual gene panel searcher.

**Availability:** The main software package of NGPsuite is freely available at https://github.com/misshie/ngp-suite/ as a multi-container Docker application supporting environments without GPUs. Feature extraction models, the reference gallery, and case metadata are separately distributed from GMDB to approved users upon application.

## 1. Introduction

Artificial intelligence-based facial analysis tools, such as GestaltMatcher can support the diagnosis of rare genetic diseases (Hsieh et al. 2022). Although GestaltMatcher is typically accessed through the GestaltMatcher Database (GMDB) web service (Hsieh et al. 2024) by ethically approved users, its FAIR-compliant architecture (Wilkinson et al. 2016) provides access to its codebase, feature extraction models, reference gallery, and metadata, enabling user-driven development. NGPsuite bridges the gap to practical on-premises deployment by providing a containerized package with a graphical user interface (GUI). This empowers clinicians to perform privacy-aware facial phenotyping locally, eliminating the need to transfer sensitive images to off-premises servers.

Previous implementations of GestaltMatcher and NGPsuite relied on the Online Mendelian Inheritance in Man (OMIM) database to identify diseases. OMIM is the authoritative reference for gene–disease relationships and reflects the gene-centric perspective of molecular genetics. However, it is a curated catalog rather than a formal ontology. OMIM assigns separate entries according to locus heterogeneity (e.g., Noonan syndrome 1, 2 and 3), but these entries are not connected by explicit `is_a` (subclass) relationships. OMIM Phenotypic Series (PS) group genetically heterogeneous conditions, but only as a single, flat level. In practice, gallery records often list a disease together with its PS. If both are treated as equivalent disease identifiers, a disease and its own supertype are reported as two independent candidates. Moreover, older gallery cases that are annotated only with a broad PS, without a molecular subtype diagnosis, cannot be placed in a consistent hierarchy with the subtype-level cases.

Orphanet (Lucano et al. 2026), by contrast, organizes its nomenclature around clinically defined disorders, with genetic subtypes placed beneath them. This reflects the phenotype-centric perspective of clinical genetics. To reconcile these modelling approaches, and the long-standing tension between “lumping” and “splitting” disease concepts, the Monarch Initiative developed the Mondo Disease Ontology (Vasilevsky et al. 2026). Mondo integrates disease concepts from OMIM, Orphanet and other resources through curated cross-references and equivalence mappings. It arranges them in a directed acyclic graph (DAG) in which a disease can have more than one parent. This structure accommodates both OMIM’s gene-specific entries and Orphanet’s broader clinical entities without discarding either perspective. It also represents conditions that arise from structural genomic variants spanning multiple genes, such as chromosomal and microdeletion syndromes, as classes in their own right rather than forcing them onto a single gene.

Mondo links phenotype and genotype through explicit, machine-readable relationships. Superclasses are given by `is_a`, and curated causal genes by `has_material_basis_in_germline_mutation_in`, which is RO_0004003 in OBO Relation Ontology (RO) (Smith et al. 2005). Mondo is openly licensed (CC BY 4.0), and its international edition provides multilingual labels, including Japanese. These properties make Mondo well suited to the goals of GestaltMatcher and NGPsuite: next-generation phenotyping (NGP) that connects clinical observation of the facial gestalt with molecular genomic diagnosis. Here, we integrated Mondo into NGPsuite by mapping the OMIM identifiers attached to GMDB cases to Mondo classes through Mondo’s own OMIM cross-references.

## 2. Implementation

### 2.1. Mapping OMIM to the Mondo Disease Ontology

In GMDB, each case was manually linked to OMIM numbers or OMIM Phenotypic Series (PS) identifiers. This had two limitations. First, OMIM assigns separate identifiers to subtypes (e.g., Kabuki syndrome 1 and Kabuki syndrome 2), and PS only groups them into a single flat level; it does not provide a multi-level disease hierarchy. Second, GMDB records frequently list a disease together with its PS (e.g., 239300, PS135900, PS239300). Treating both as equivalent would report a disease and its own supertype as two independent syndromes.

To move to a Mondo-centric architecture, we developed a preprocessing pipeline based on the Mondo Disease Ontology international edition, converted to OBO with ROBOT. The pipeline maps GMDB OMIM identifiers to Mondo IDs through the OMIM and OMIM PS database cross-references (xrefs) of non-obsolete Mondo classes, so no manually curated translation table is needed. In Mondo, these xrefs represent equivalence mappings: of the 10,518 such xrefs in the bundled release, 10,381 are annotated as `MONDO:equivalentTo` and the remaining 137 as `MONDO:equivalentObsolete` (equivalence to an OMIM entry that OMIM has since retired). Broader, narrower or otherwise approximate matches are not used, and each OMIM identifier resolves to a single Mondo class. Plain OMIM numbers take precedence, and PS identifiers are used only when no plain OMIM number resolves. A PS is not lost, because it reappears as a Mondo superclass. When no OMIM identifier resolves, the pipeline falls back to the record’s gene symbols and uses Mondo’s curated gene–disease relationships.

Of the 17,566 frontal-face images adopted for the v1.1.4 gallery, 17,303 (98.5%) received at least one Mondo ID: 15,330 through OMIM and 1,973 through the gene fallback. Gene-derived assignments may carry several Mondo IDs and are labelled as gene-derived in the user interface, to distinguish them from OMIM-derived diagnoses. With Mondo IDs as the primary key, disease names (including Japanese labels in the Mondo international edition) and parent and grandparent classes are resolved at runtime from the OBO file bundled with NGPsuite, using `is_a` relationships. The remaining 263 images belong to genes for which Mondo has no disease entry (e.g., *PSMC3*). They have no Mondo ID and are kept in the ranking, grouped by their gene symbol.

The Mondo integration does not modify the feature extraction models, the gallery encodings, or the distance computation inherited from GestaltMatcher-Arc v1.1.4; the ranking of individual gallery images is therefore identical to that of the upstream GestaltMatcher-Arc v1.1.4 implementation. The integration changes only how gallery matches are labelled and aggregated into syndrome- and gene-level rankings.

### 2.2. Pre-computed Subtype Expansion

Some GMDB gallery images have no `gene_names`, typically because only a parent disease was recorded. The upstream GestaltMatcher pipeline resolved such records by expanding OMIM Phenotypic Series into one gene-level entry per candidate gene when the metadata pickle was built. NGPsuite v0.2.0 keeps this static, build-time design but derives the candidates from Mondo instead of OMIM Phenotypic Series. (An interim runtime step that merged each record into its closest candidate gene was removed in favour of this approach.)

For each image without `gene_names`, the builder applies a fixed rule order using only Mondo’s curated `has_material_basis_in_germline_mutation_in` relationships. Chromosomal disorders are left as `gene_unresolved`. A term with exactly one causal gene is filled with that gene (e.g., Kabuki syndrome 1 → *KMT2D*). A term with no causal gene of its own whose `is_a` descendants carry candidate genes, or a term with several causal genes, is marked `subtype_expanded` (e.g., Kabuki syndrome → *KMT2D* and *KDM6A*). In that case the record is split into separate `gene_level` entries, one per candidate. These entries share the image’s gestalt distance and merge into existing gene IDs, so the GENES table lists every candidate gene without duplicates. Because the expansion is done in the pickle, no gene inference is required at prediction time.

### 2.3. Resolving Disease-name Placeholders in the Gene Ranking

Some gallery images have no causal gene annotation in GMDB (empty `gene_names`). The legacy metadata builder used the disease name as a stand-in gene symbol for these images. We call these entries disease-name placeholders; they are unrelated to biological pseudogenes. As a result, disease names such as Williams syndrome or Kabuki syndrome 1 appeared as rows in the gene ranking. We resolve these placeholders using only Mondo’s curated `has_material_basis_in_germline_mutation_in` relationships; synonym-based gene hints are not used.

Each of the 2,867 gallery images without a gene annotation is classified according to a fixed rule order:

**Rule 1**. Chromosomal disorders are kept unresolved. Terms that descend from chromosomal disorder (MONDO:0019040) or aneuploidy (MONDO:0700064) and have no causal gene of their own are not assigned a gene. This prevents a condition such as Prader-Willi syndrome from being attributed to the single-gene disorder beneath it in Mondo (Schaaf-Yang syndrome, *MAGEL2*).

**Rule 2**. Single-gene fill (1,171 images). When the term itself has exactly one curated causal gene, the image is merged into that gene’s entry (e.g., Kabuki syndrome 1 → *KMT2D*).

**Rule 3**. Subtype expansion (610 images), as described in Section 2.2.

**Rule 4**. Unresolved (1,086 images). All remaining images, including the chromosomal disorders from Rule 1 (e.g., Williams syndrome), keep their disease name and are explicitly labelled as “gene unresolved” in the gene ranking.

### 2.4. System Architecture and Interoperability

The NGPsuite backend was upgraded to integrate GestaltMatcher-Arc v1.1.4 (Hustinx et al. 2023). Facial gestalt encoding uses an ensemble of three feature-space models, all based on ArcFace networks pretrained on the Glint360K face-recognition dataset and producing 512-dimensional embeddings. Face detection and alignment are handled beforehand by a separate RetinaFace model (`Resnet50_Final.pth`), which is not part of the feature-space ensemble.

- Model 1 (m0) — GMDB-finetuned ResNet-50 (`s1_glint360k_r50_512d_gmdb__v1.1.4_bs64_size112_channels3_last_model.pth`): An iResNet-50 backbone initialized from Glint360K weights and finetuned on GestaltMatcher Database (GMDB) v1.1.4 images (batch size 64, 112×112 RGB input). Finetuning adapts the embedding space from personal identity to syndromic facial gestalt. As a PyTorch checkpoint, it returns both classification logits and the 512-d embedding; only the embedding is used for matching.
- Model 2 (m1) — GMDB-finetuned ResNet-100 (`s2_glint360k_r100_512d_gmdb__v1.1.4_bs128_size112_channels3_last_model.pth`): A deeper iResNet-100 backbone, also initialized from Glint360K and finetuned on GMDB v1.1.4 (batch size 128, 112×112 RGB input). Its larger capacity complements Model 1 with a different representation of the same syndromic signal. Like Model 1, it outputs logits and an embedding, and only the embedding is used.
- Model 3 (m2) — Pretrained ResNet-100, not finetuned (`glint360k_r100.onnx`): The original InsightFace iResNet-100 trained on Glint360K only, loaded from ONNX and converted to PyTorch at startup. It has never seen GMDB data and returns only a 512-d embedding. It contributes general-purpose facial-similarity features that are independent of the GMDB training distribution, which stabilizes the ensemble.

For each query, the aligned face is encoded once by each model, without test-time augmentation. Cosine distances to the gallery encodings are computed per model and then averaged across the three models to rank gallery images, syndromes, genes and patients.

The Mondo OBO file is bundled directly within the NGPsuite Docker container and parsed at application startup. This initialization constructs the syndrome indices, parent and grandparent hierarchical trees, and extracts localized disease labels using `skos:altLabel`. The backend API was modified to return `mondo_id` and hierarchical lineages. Facial images and their feature vectors are processed exclusively on the local server. The only information transmitted to an external service is the optional list of HPO terms submitted to the PubCaseFinder API, which contains neither images nor patient identifiers. On the frontend, utilizing the Mondo ID as the primary key improved interoperability. For example, when querying the PubCaseFinder API using three HPO terms, matching by Mondo ID successfully ranked 1,396 out of 1,603 (87.1%) returned syndromes, compared to only 974 when relying solely on OMIM identifiers.

### 2.5. Exporting Feature Vectors and Metadata in JSON

To support local database expansion and collaborative research, NGPsuite introduces an experimental “Gallery Add” JSON export function. This feature packages the 512-dimensional feature vectors computed by the three AI models alongside user-provided phenotypic metadata (e.g., Image ID, Patient ID, OMIM ID, Mondo ID, Gene Entrez ID). Raw facial images are excluded from the export. Sharing feature vectors instead of facial images substantially reduces privacy risks. Although reconstruction of facial appearance from such embeddings is technically difficult, it cannot be ruled out completely. We therefore envisage that feature vectors and associated metadata be exchanged under controlled-access conditions, such as among institutions covered by a multi-institutional ethics review or among authorized GMDB users, enabling collaborative expansion of reference galleries while respecting data governance requirements.

As detailed in Table 1, the schema ensures structured storage of representations from m0, m1, and m2, facilitating downstream analysis and custom gallery construction.

**Table 1.**
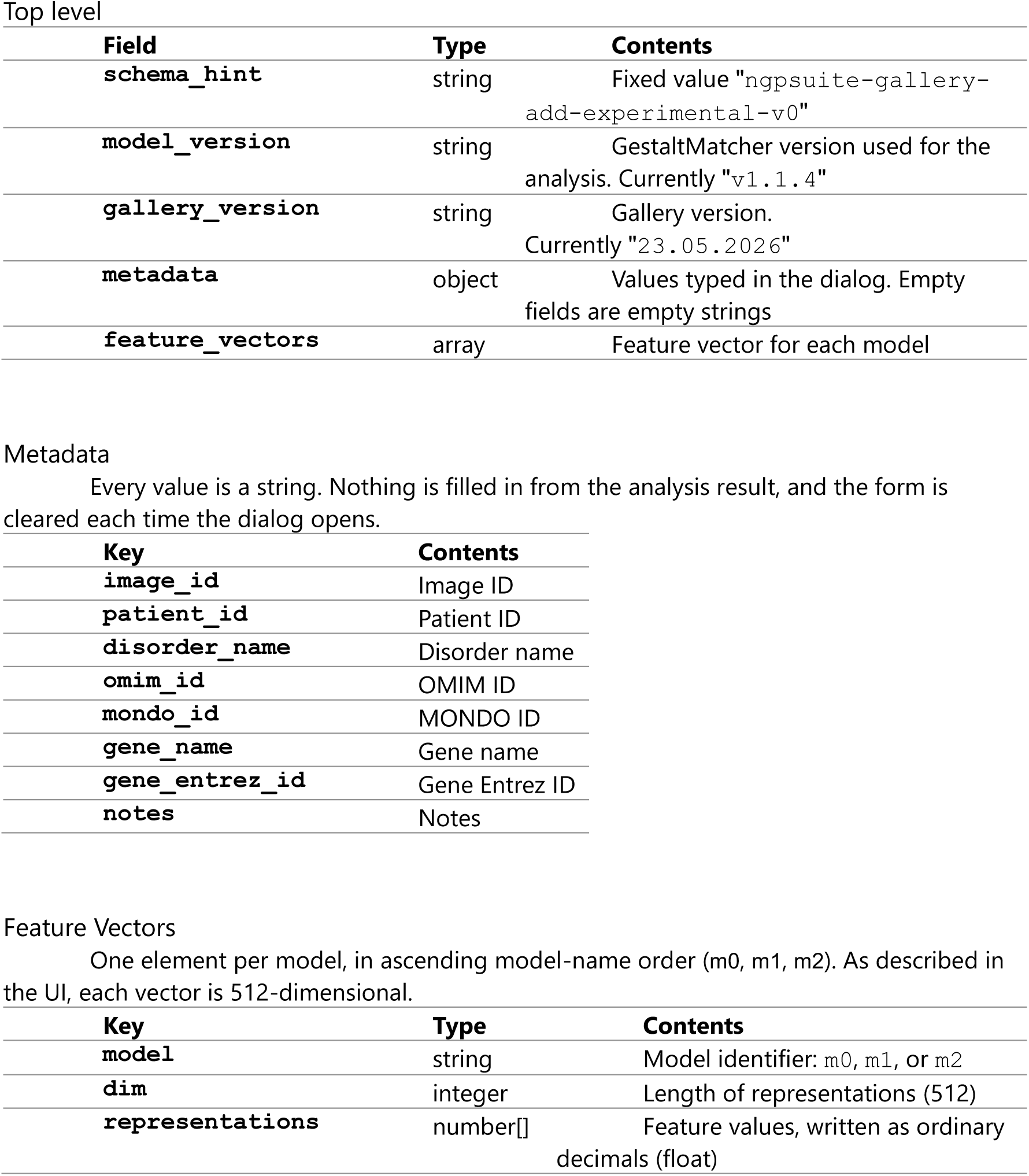
JSON schema of exported feature vectors and metadata.

## 3. Usage and Output

### 3.1. Hierarchical Visualization in the GUI

As shown in Figure 1, the Syndromes tab, driven by the Mondo integration, dynamically displays the direct parent (1-level higher) and grandparent (2-level higher) terms for each candidate disorder. This hierarchical visualization allows clinicians to adjust the diagnostic granularity directly within the results view. For instance, if the model prioritizes a specific rare subtype such as *Cornelia de Lange syndrome 6*, the interface concurrently displays the parent term (*Cornelia de Lange syndrome*) and grandparent term (*syndromic disease*), providing broader clinical context.

**Figure 1.**
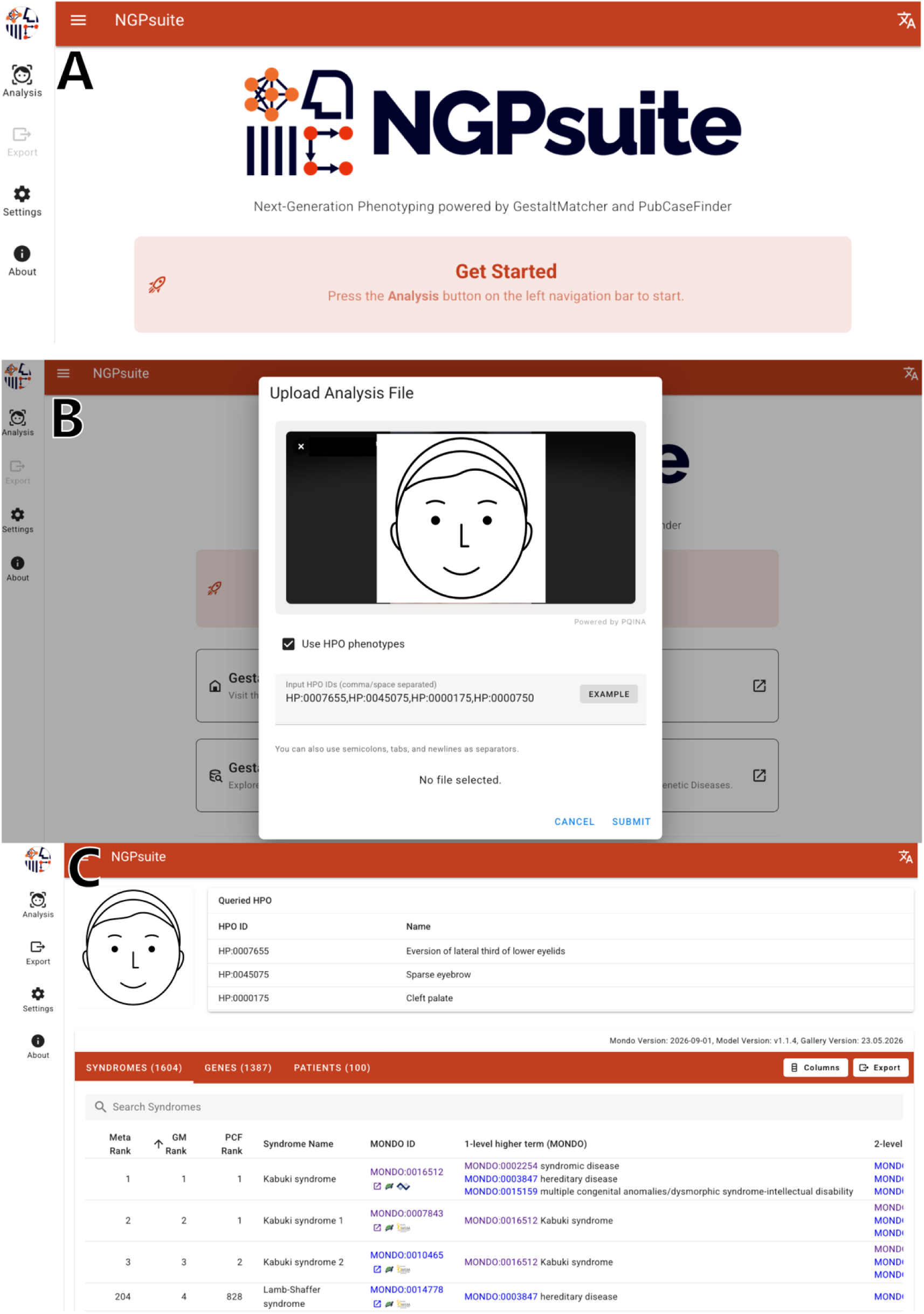
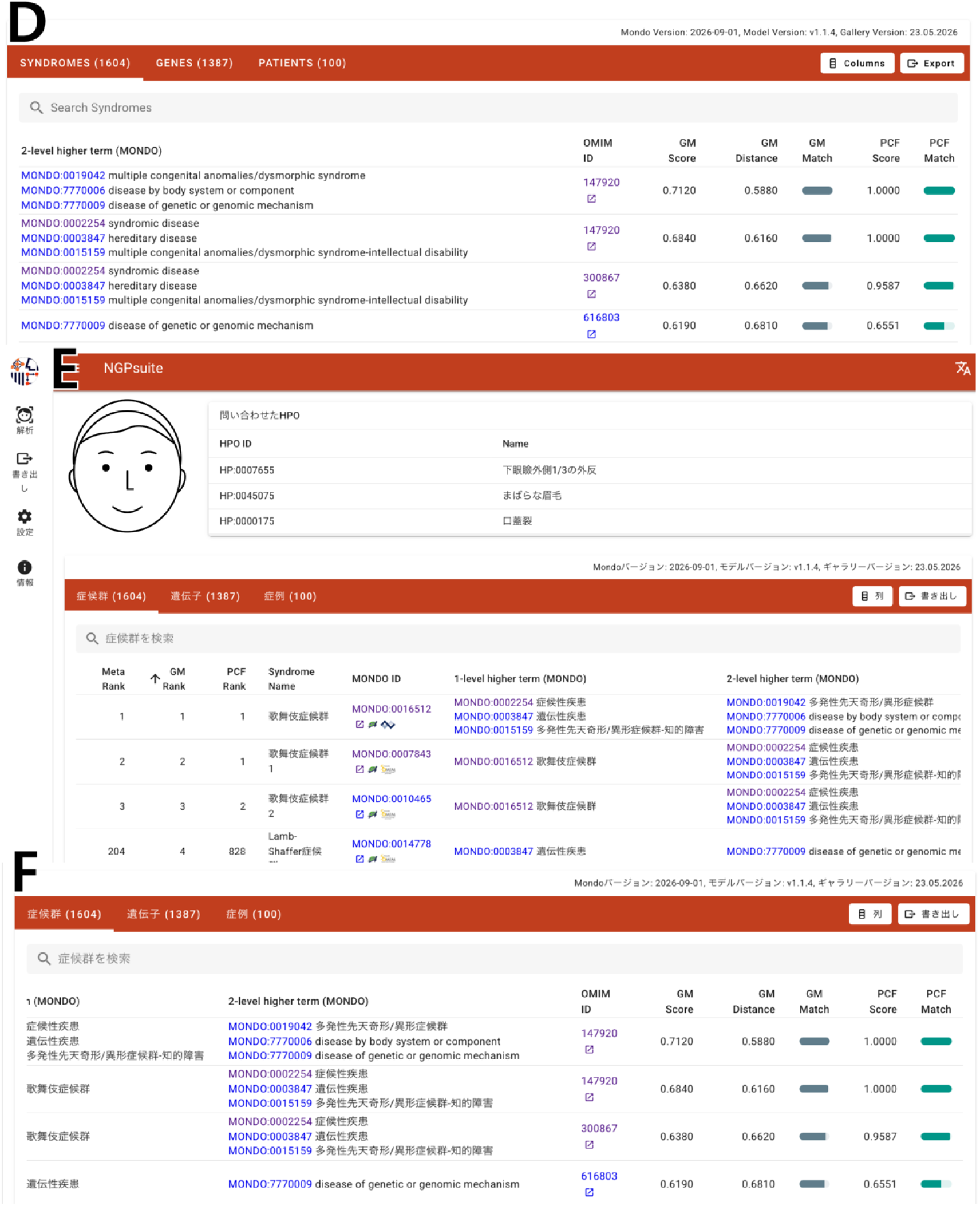
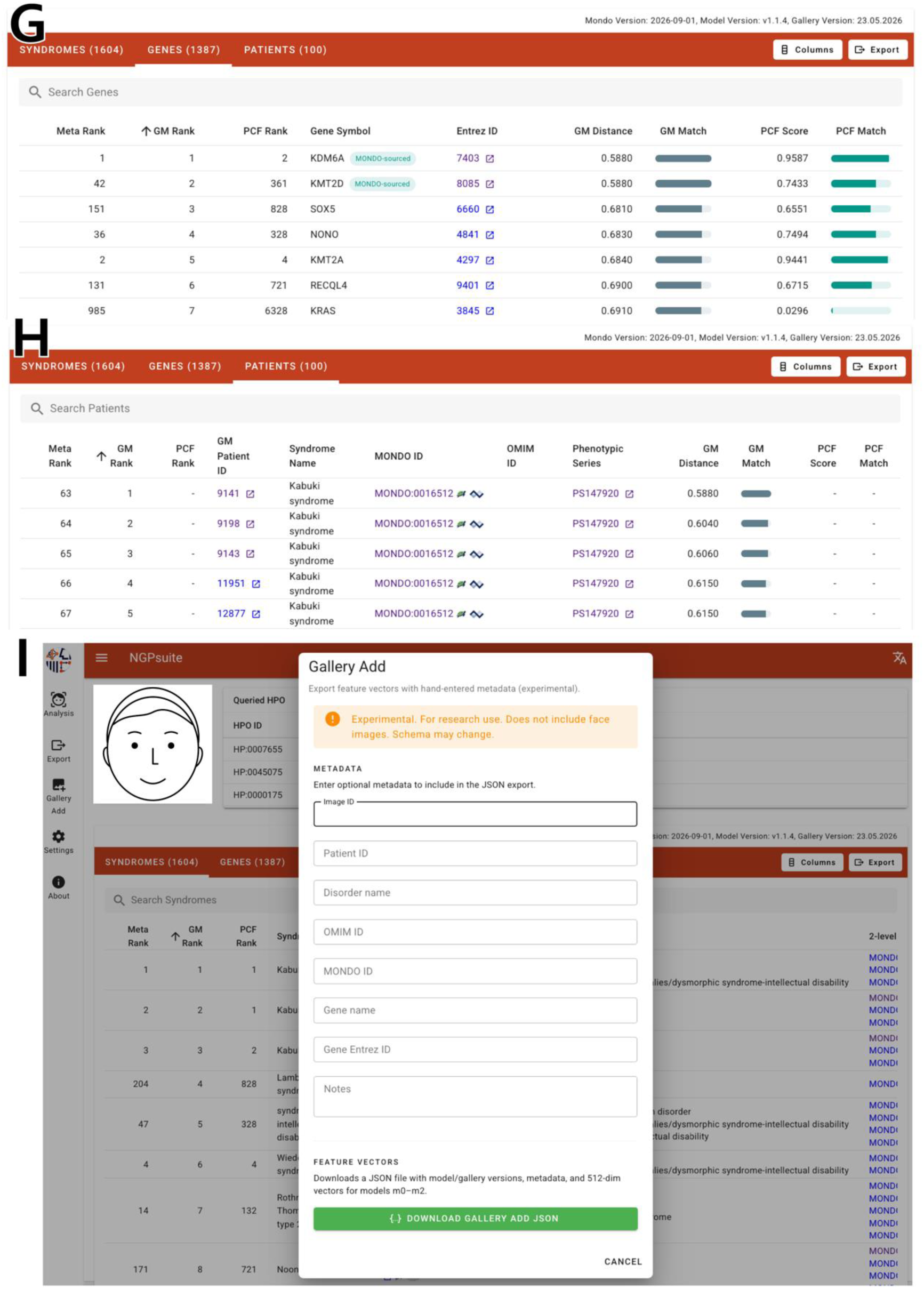
NGPsuite version 0.2.0 screenshots.

### 3.2. Clinical Interoperability

The use of Mondo IDs enables direct links to external knowledge bases. Users can navigate from the results table to the PubCaseFinder PanelSearch (Shin et al. 2025) (to explore associated gene panels), NanbyoData [https://nanbyodata.jp/] (for Japanese rare disease guidelines), and OMIM entries.

### 3.3. Secure Data Export and Management

To facilitate multidisciplinary case conferences and subsequent genomic analyses, NGPsuite provides offline export capabilities. Users can export the ranked candidate lists as Excel, JSON, or tab-delimited text files without relying on external services, which supports the integration of facial phenotyping into local diagnostic workflows.

A facial image used for the analysis in this figure was replaced by a dummy image. The original image, from a patient with Kabuki syndrome 1, was obtained from GMDB (case ID: 2054, image ID: 2802) and was originally published by Cuscó et al. (2008) (Cuscó et al. 2008). Typical phenotypes of Kabuki syndrome were converted to HPO terms and used for the analysis. **A**, Home screen of NGPsuite accessible via web browsers. The default address is https://localhost/. **B**, File uploading dialog. A facial image can be uploaded to the backend on-premises server by using drag-and-drop or the file selector dialog. Optionally, phenotypes encoded as HPO terms can be sent to the external PubCaseFinder service; the facial image itself is never transmitted outside the local server. **C**, Analysis results in the SYNDROMES tab. **D**, Screenshot scrolled to the right end of panel C. **E**, The SYNDROMES tab switched to the locale in Japanese using the upper right icon. **F**, Screenshot scrolled to the right end of panel E. **G**, Results in the GENES tab. **H**, Results in the PATIENTS tab. **I**, Experimental function to export the feature vectors and metadata of an analyzed case as a JSON file. This function can be turned on using the setting dialog.

## 4. Limitations and future work

This report describes the software implementation and its technical validation. The feature extraction models and image-level ranking are inherited unchanged from GestaltMatcher-Arc v1.1.4. The diagnostic performance of GestaltMatcher has been reported previously (Hsieh et al. 2022; Hustinx et al. 2023), but those evaluations used earlier versions of the models and reference gallery; although comparable performance is expected for image-level matching, it has not been re-evaluated with the current gallery in this study. Furthermore, the effect of Mondo-based aggregation on syndrome- and gene-level rankings has not yet been systematically evaluated using clinical cases. NGPsuite is intended to assist, not replace, the clinical judgment of trained clinical geneticists, and its outputs should be interpreted together with clinical findings and genetic testing results. A systematic evaluation using real-world clinical cases is planned.

## 5. Conclusion

The Mondo Disease Ontology is continuously updated, often involving large-scale restructuring to reflect community consensus and international translations. The NGPsuite development team remains committed to actively tracking and integrating these latest ontology updates. By embedding the machine-readable Mondo Disease Ontology into an on-premises deployment framework, NGPsuite v0.2.0 extends the utility of AI-driven facial phenotyping. The static resolution of complex genetic metadata and the real-time hierarchical display address several limitations of flat disease databases. NGPsuite enables institutions with strict data governance policies to integrate privacy-aware, interoperable facial analysis into their local genomic diagnostic environments.

## Author Contributions

H.M.: Conceptualization, Software (NGPsuite), Data curation, Methodology, Visualization, Writing – original draft, Writing – review & editing, Funding acquisition. T.-C.H.: Conceptualization, Software (GestaltMatcher), Data Curation, Resources (GestaltMatcher models and GMDB data), Methodology, Writing – review & editing, Funding acquisition. T.F.: Conceptualization, Software (PubCaseFinder, PanelSearch), Resources (Mondo international edition), Methodology, Writing – review & editing. T.T.: Methodology, Writing – review & editing. A.Y.: Methodology, Writing – review & editing. All authors read and approved the final manuscript.

## Data Availability

All data produced are available online at https://github.com/misshie/ngp-suite.

## Acknowledgement

We would like to thank the organizers and participants of BioHackathon 2024, 2025, and 2026, supported by the Database Division for Life Science (DBCLS) of the BioData Science Initiative (BSI), National Institute of Genetics (NIG), under the Research Organization of Information and Systems (ROIS), for providing a collaborative environment that significantly contributed to the development of this study. This work was supported by JSPS Bilateral Program Number JPJSBP220263603 and Deutsche Forschungsgemeinschaft (DFG, German Research Foundation) [project number 578256774; grant number HS 111/5-1]. We also extend our sincere gratitude to the GMDB team and the GestaltMatcher Advisory Board for providing access to valuable resources and for their continuous support. Finally, the authors appreciate the cooperation of all participants and their families in GMDB.

## Ethical Statement

This study used facial images and metadata from the GestaltMatcher Database (GMDB) under an approved data access agreement. The advisory board of the GMDB approved the use of GMDB data for this work on November 10, 2023. The Clinical Research Ethics Committee of Nagasaki University Hospital gave ethical approval (#24091201) for this work on September 12, 2024. The image analyzed in Figure 1 was derived from a previously published case (Cuscó et al. 2008), for which consent had been obtained by the original authors, and is not reproduced in this article. No new patient data were collected for this study.

## Data Availability

The NGPsuite source code is available at https://github.com/misshie/ngp-suite/. Feature extraction models, the reference gallery, and case metadata are available from GMDB to approved users upon application.

